# Cardiac Medication Exposure and Long-Term Outcomes in Patients with Fontan Circulation: Insights from the Pediatric Heart Network Fontan Cohort

**DOI:** 10.64898/2026.12.10.26370187

**Authors:** Ali Abdulkarim, Sharon Chen, Lauren A. Sarno, Michelle S. Ploutz, Linda M. Lambert, John B. Cannon, Angela Presson, Eric R. Griffiths, Richard V. Williams

## Abstract

**Background:** Patients with Fontan circulation face progressive risk of Fontan failure, heart transplantation, and premature death. We evaluated associations between cardiac medication exposure and long-term outcomes in the Pediatric Heart Network (PHN) Fontan cohort.

**Methods:** Using the PHN Fontan Public Use Dataset (Fontan 1 [F1], N=546; Fontan 3 [F3], N=373), Cox regression evaluated F1 cardiac medication exposure as a predictor of death or transplantation, adjusting for ventricular morphology, years since Fontan, and study site. Persistent exposure (documented use of the same medication class at both F1 and F3) was modeled against ventricular dysfunction and percent-predicted peak oxygen consumption (VO_2_) at F3.

**Results:** Among 545 participants, 69 died or underwent transplantation (median follow-up, 15.5 years). In adjusted models, F1 exposure to diuretics (hazard ratio [HR], 5.3 [95% CI, 3.1– 9.0]) and mineralocorticoid receptor antagonists (HR, 14.3 [95% CI, 6.1–33.6]) was associated with worse transplant-free survival. Angiotensin-converting enzyme inhibitor and cardiac glycoside exposure were not associated with improved transplant-free survival. Each additional cardiac medication class was associated with higher hazard (HR, 1.8 [95% CI, 1.5–2.0]). Persistent diuretic exposure was associated with an 8.5 percentage-point lower peak VO_2_ at F3 (95% CI, −15.6 to −1.4).

**Conclusions:** Diuretic and mineralocorticoid receptor antagonist exposure identified Fontan patients at highest risk of death or transplantation, and persistent diuretic exposure was associated with reduced exercise capacity. These associations likely reflect more severe Fontan disease rather than medication harm, identifying a subgroup warranting intensive surveillance.

**Clinical Perspective:** *What Is New?:*

- In the multicenter Pediatric Heart Network Fontan cohort followed for a median of 15.5 years, diuretic and mineralocorticoid receptor antagonist exposure at the Fontan 1 visit was associated with a substantially higher risk of death or heart transplantation.
- Persistent diuretic exposure at both the Fontan 1 and Fontan 3 visits was associated with an 8.5 percentage-point lower percent-predicted peak oxygen consumption at Fontan 3.

*What Are the Clinical Implications?*

- Diuretic exposure and the number of cardiac medication classes are readily available markers that may identify patients with Fontan circulation who warrant intensive surveillance and consideration for advanced therapies.
- These associations most likely reflect more severe Fontan disease rather than direct medication harm.

## INTRODUCTION

The Fontan operation enables survival of patients with functionally univentricular hearts into adolescence and adulthood, but may be followed by progressive Fontan failure with multisystem sequelae including ventricular dysfunction, atrioventricular valve regurgitation, atrial arrhythmia, thromboembolism, protein-losing enteropathy, Fontan-associated liver disease, and lymphatic abnormalities.^1,2^ In the initial Pediatric Heart Network (PHN) Fontan Cross-Sectional Study (Fontan 1 or F1).^3^ a cohort of 546 adolescent Fontan patients was comprehensively characterized, undergoing echocardiography, exercise testing, administration of quality of life questionnaires, and extensive medical record review. At a mean follow-up of 9.4 years, this evaluation was repeated in 373 consenting survivors from the original cohort (Fontan 3 or F3).^4^ An interim, questionnaire-based evaluation was also performed (Fontan 2 or F2).^5^ Transplant-free survival at F3 was 90%, and the surviving cohort demonstrated significant declines in measured ventricular performance and exercise capacity.^4^ In addition, they identified poor exercise performance and elevated BNP at F1 as independent predictors of interim mortality or transplantation, but their analysis did not address the role of cardiac medication exposure as a predictor of these outcomes.

The evidence on indications for and efficacy of cardiac medication therapy in Fontan circulation remains limited. No randomized controlled trial has demonstrated a definitive survival benefit for any cardiac medication class, and prescribing patterns vary substantially across centers in the absence of clear practice guidelines.^6,7^ Small trials of ACE inhibitors,^8,9^ beta blockers,^10,11^ and mineralocorticoid receptor antagonists (MRA)^12^ have not consistently demonstrated benefit on surrogate outcome measures of exercise capacity, ventricular function, or biomarker profiles. The FUEL and RUBATO randomized trials evaluating pulmonary vasodilator therapy yielded mixed results on submaximal and peak exercise capacity.^13,14^

In the current study, a secondary analysis of the PHN Fontan Public Use Dataset was performed to evaluate associations between cardiac medication exposure at the time of F1 and outcomes within the same previously characterized cohort for survival and functional decline. Our specific aims were to (1) evaluate cardiac medication exposure at the time of F1 as a predictor of transplant-free survival, and (2) evaluate persistent medication exposure at both the F1 and F3 timepoints as a predictor of ventricular dysfunction and exercise capacity at F3. We hypothesized that exposure to cardiac medications, particularly diuretics, as markers of circulatory congestion, would identify the Fontan patients at highest risk of adverse outcomes.

## METHODS

### Data availability

The data analyzed in this study are publicly available as the Pediatric Heart Network Fontan Cross-Sectional Studies Public Use Dataset.

### Data source and study population

A secondary analysis of the PHN Fontan Cross-Sectional Studies Public Use Dataset was performed. The dataset includes three sequential cross-sectional assessments of the same cohort of patients with Fontan circulation enrolled at seven North American centers: F1 (2003–2004, N = 546), an interim survey-based visit (F2), and F3 (2014–2018, N = 373). The design, enrollment, and assessments performed during the F1 and F3 studies have been previously described.^3,4^ The present analysis used the publicly available, de-identified dataset; the original F1 and F3 protocols were approved by the institutional review board at each participating center, and informed consent was obtained from participants or their parents or guardians at the time of the original studies. Because only de-identified data were used, the University of Utah Institutional Review Board determined that this analysis was exempt from review (IRB_00196715).

### Cardiac medication classification

Cardiac medications at F1 and F3 were classified into the following classes for analysis: ACE inhibitors; cardiac glycosides (digoxin); loop or thiazide diuretics; MRA; beta blockers; antiarrhythmics; and antithrombotic therapy. Antithrombotic therapy was further subdivided into none, single antiplatelet therapy (aspirin or clopidogrel), and “intensive” antithrombotic therapy (defined as any regimen beyond single antiplatelet therapy, including warfarin, direct oral anticoagulants, low-molecular-weight heparin). For each participant, we calculated a cardiac medication burden defined as the count of distinct cardiac medication class exposure at each time point (F1 and F3, range 0–≥5).

*Persistent medication exposure was defined as documented use of a medication class at both the F1 and F3 timepoints* among participants who survived to and were re-evaluated at F3.

Persistent exposure was evaluated for the three medication classes with sufficient numbers to support analysis: ACE inhibitors, cardiac glycosides, and diuretics (loop or thiazide).

### Outcomes

The primary outcome was transplant-free survival, defined as the composite of all-cause mortality or heart transplantation. Events were identified from the F2 and F3 dataset fields and from annual interim follow-up records. Time zero (T^0^) was the date of F1 evaluation; participants who did not experience the composite endpoint were censored at last known contact within the dataset. Secondary outcomes assessed at F3 were (a) any systolic ventricular dysfunction (defined as EF < 55% of the systemic ventricle by echocardiogram or cardiac MRI) and (b) peak VO^2^ (% predicted) from cardiopulmonary exercise testing.

### Statistical analysis

Continuous variables are summarized as mean (standard deviation); categorical variables as n (%) or n/N (%) when within-visit missingness reduced the denominator. Transplant-free survival was modeled using Cox proportional hazards regression with T^0^ at F1 enrollment. For each cardiac medication class, our primary multivariable model adjusted for ventricular morphology, years since Fontan completion at the F1 visit, and study site, with each medication class entered separately. As a sensitivity analysis, we adjusted for systolic ventricular dysfunction and moderate or severe AVVR at F1 (and for the cardiac glycoside and beta blocker models, any arrhythmia at F1). Because AVVR and ventricular dysfunction may be on the causal pathway between underlying Fontan circulatory failure and medication exposure rather than upstream, the primary model was specified as the more interpretable test of the medication–outcome association; the sensitivity model was specified to evaluate whether the observed associations were entirely mediated by these echocardiographic features. The MRA analysis was not extended to the sensitivity model owing to the small number of participants exposed at F1 (n = 27). Cardiac medication burden was modeled as a continuous variable (per +1 class).

Years since Fontan was modeled as a linear term; sensitivity analyses using a restricted cubic spline with 4 knots placed at the 5^th^, 35^th^, 65^th^, and 95^th^ percentiles produced consistent estimates. The proportional hazards assumption was verified using scaled Schoenfeld residuals; multicollinearity was assessed using variance inflation factors (all < 5). As a sensitivity analysis we additionally fit a Cox model with T^0^ at the date of Fontan completion and left truncation at F1 enrollment; estimates were consistent with the primary analysis.

Systolic ventricular dysfunction at F3 was modeled using logistic regression and peak VO^2^ (% predicted) using linear regression. Univariable models were fit for each medication class with persistent exposure as the independent variable. Multivariable models adjusted for ventricular morphology, years since Fontan completion at the F3 visit, moderate or severe AVVR at F3, and study site. Estimates are reported as odds ratios or β coefficients with 95% confidence intervals. Statistical significance was defined as *P*<0.05. All analyses were performed in Stata version 19.5 (StataCorp).

## RESULTS

### Cohort characteristics at Fontan 1

Baseline characteristics at F1 are summarized in **Table 1**. The cohort included 546 participants with a mean age of 11.9 ± 3.4 years at the F1 visit and a mean of 8.5 ± 3.5 years since Fontan completion. Sixty percent were male. Ventricular morphology was left in 48.5%, right in 33.7%, and mixed in 17.8%. Echocardiographic findings, available in a subset of participants, identified systolic ventricular dysfunction in 39.6% (178/450), diastolic dysfunction in 72.4% (236/326), moderate or severe AVVR in 18.9% (100/528), and moderate or severe semilunar valve regurgitation in 8.9% (28/314). Arrhythmia was reported in 20.4% (111/545). Lifetime procedural history after Fontan procedure prior to F1 enrollment included one or more surgical procedures in 22.5% and one or more catheter interventions in 48.2%.

**Table 1.** Baseline characteristics of the Fontan cohort at the Fontan 1 visit. Demographics, anatomy, clinical findings, procedural history, and cardiac medication use at study enrollment (N = 546).

| **Characteristic** | **Fontan 1 (N = 546)** |
|---|---|
| ***Demographics and anatomy*** |  |
| Age at visit, y, mean (SD) | 11.86 (3.41) |
| Age at Fontan, y, mean (SD) | 3.41 (2.10) |
| Years since Fontan, mean (SD) | 8.45 (3.45) |
| Male sex, n (%) | 329 (60.3) |
| Left ventricular morphology, n (%) | 265 (48.5) |
| Right ventricular morphology, n (%) | 184 (33.7) |
| Mixed ventricular morphology, n (%) | 97 (17.8) |
| ***Medication burden, n (%)*** |  |
| No medications | 60 (11.0) |
| One medication | 136 (24.9) |
| ≥2 medications | 350 (64.1) |
| No cardiac medication | 72 (13.2) |
| One cardiac medication | 176 (32.2) |
| ≥2 cardiac medications | 298 (54.6) |
| ***Thromboembolic events, n/N (%)*** |  |
| Stroke | 11/546 (2.0) |
| Thrombosis | 42/546 (7.7) |
| Stroke or thrombosis | 48/546 (8.8) |
| ***Ventricular function, n/N (%)*** |  |
| Any ventricular dysfunction | 178/450 (39.6) |
| Diastolic dysfunction | 236/326 (72.4) |
| ***Valvular regurgitation, n/N (%)*** |  |
| Common AVV regurgitation, moderate or severe | 100/528 (18.9) |
| Semilunar valve regurgitation, moderate or severe | 28/314 (8.9) |
| ***Rhythm, n/N (%)*** |  |
| Any arrhythmia | 111/545 (20.4) |
| ***Procedural history†*** |  |
| ≥1 surgical procedure, n/N (%) | 123/546 (22.5) |
| Surgical procedures, mean (SD) | 0.40 (0.97) |
| ≥1 catheter intervention, n/N (%) | 263/546 (48.2) |
| Catheter interventions, mean (SD) | 0.84 (1.17) |
| ***Current cardiac medication use, n (%)*** |  |
| Antithrombotic: none | 174 (32.0) |
| Antithrombotic: aspirin or clopidogrel | 295 (54.2) |
| Antithrombotic: intensive | 75 (13.8) |
| ACE inhibitor | 313 (57.8) |
| Cardiac glycoside (digoxin) | 144 (26.4) |
| Loop or thiazide diuretic | 83 (15.2) |
| Mineralocorticoid receptor antagonist | 27 (5.0) |
| Beta blocker | 19 (3.5) |
| Antiarrhythmic | 19 (3.5) |

*Values are mean (SD) or n (%) or n/N (%). Denominators (n/N) are shown when within-visit missing data make the denominator smaller than the cohort N (e.g., echocardiographic assessments). Sex and ventricular morphology are time-invariant.*
<sup>†</sup> Procedural counts at Fontan 1 represent *lifetime* procedures performed before study enrollment, not interval events.
Intensive antithrombotic therapy denotes any regimen beyond single antiplatelet therapy with aspirin or clopidogrel (e.g., warfarin, direct oral anticoagulants, low-molecular-weight heparin, or dual antiplatelet therapy).
**Abbreviations:** ACE, angiotensin-converting enzyme; AVV, atrioventricular valve; SD, standard deviation.

Most participants were on cardiac medications at F1: 86.8% had exposure to at least one cardiac medication, and 54.6% had exposure to ≥2 cardiac medication classes. The most frequent cardiac medication class exposures were ACE inhibitors (57.8%), cardiac glycosides (26.4%), and loop or thiazide diuretics (15.2%). MRA, beta blocker, and antiarrhythmic use were each ≤5%. The majority of participants received single-antiplatelet antithrombotic therapy (54.2%), and 13.8% received intensive antithrombotic therapy.

### Transplant-free survival from Fontan 1

Of 545 evaluable participants (one excluded for a missing event date), 69 experienced the composite endpoint of death or heart transplantation over 7,667 person-years of follow-up, for an incidence rate of 9.0 events per 1,000 person-years. The median follow-up time from F1 enrollment was 15.5 years (range 0.04–19.2), extending the follow-up window initially reported by Atz et al.,^4^ which identified 54 events through March 2016. Kaplan–Meier estimates of transplant-free survival were 96.5% (95% CI, 94.6–97.7) at 5 years, 92.0% (95% CI, 89.4–94.0) at 10 years, and 87.0% (95% CI, 83.6–89.8) at 15 years from F1 enrollment. Event accrual was approximately linear, without a clear inflection point (**Figure 1**).

**Figure 1.**
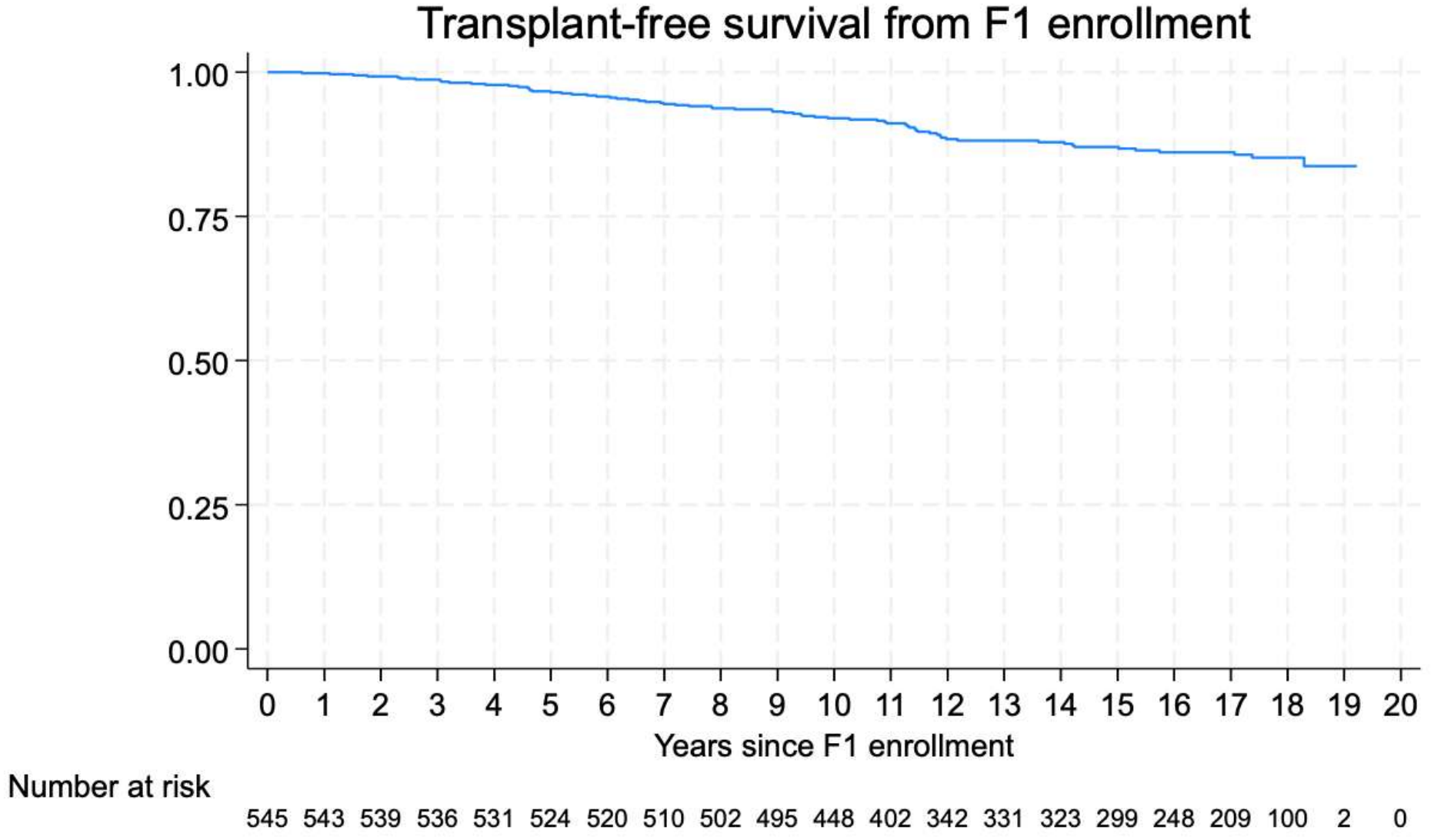
Kaplan-Meier estimate of 19.2 year transplant-free survival following F1 enrollment (N = 545). Cumulative transplant-free survival probability over 19 years from F1 enrollment, demonstrating a steady, gradual decline from 1.00 at baseline (N = 545) to approximately 0.84 at Year 19 (N = 2), with the number of individuals remaining at risk listed below the horizontal axis.

On a Fontan-surgery time scale with left truncation at F1 enrollment, cumulative incidence of death or transplantation was 4.4% (95% CI, 2.1–9.1) at 10 years, 8.3% (95% CI, 5.3–12.7) at 15 years, 13.3% (95% CI, 9.9–17.7) at 20 years, and 17.1% (95% CI, 13.3–21.8) at 25 years post-Fontan, consistent with the primary analysis on the F1-enrollment time scale.

### Association of Fontan 1 medication exposure with transplant-free survival

Cox regression estimates are presented in **Table 2** and illustrated in **Figure 2**. On univariable analysis, F1 exposure to MRA was the strongest predictor of the composite endpoint (HR 12.4; 95% CI, 7.3–21.0; *P*<0.001), followed by diuretics (HR 6.0; 95% CI, 3.7–9.7; *P*<0.001), ACE inhibitor (HR 2.0; 95% CI, 1.2–3.4; *P*=0.01), and cardiac glycoside (HR 1.8; 95% CI, 1.1–3.0; *P*=0.02). Beta blocker exposure was not associated with survival (univariable HR 0.7; 95% CI, 0.18–3.0; *P*=0.70).

**Figure 2.**
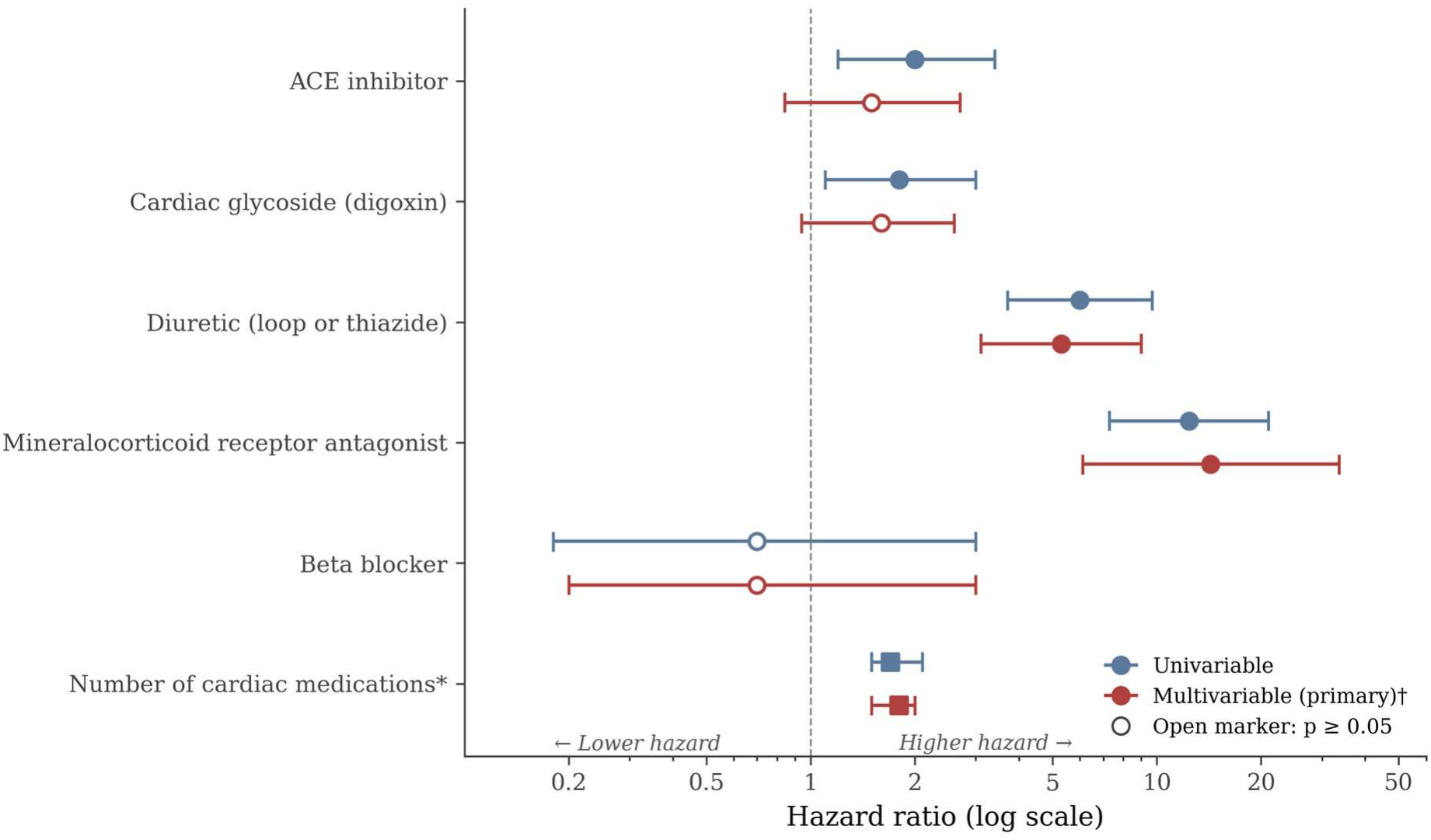
Forest plot of hazard ratios for transplant-free survival by Fontan 1 cardiac medication exposure. Univariable estimates (blue) and primary multivariable estimates (red; adjusted for ventricular morphology, years since Fontan, and study site) are shown for each cardiac medication class and for cardiac medication burden. Closed markers indicate *P*<0.05; open markers indicate *P*≥0.05. Horizontal lines represent 95% confidence intervals. *Number of cardiac medications modeled as a continuous variable (per +1 class).

**Table 2.** Association of cardiac medication exposure at Fontan 1 with transplant-free survival. Cox proportional hazards regression of transplant-free survival from the Fontan 1 study visit (N = 545; 69 composite events of death or heart transplantation over 7,667 person-years of follow-up).

| **Medication exposure at Fontan 1** | **Univariable**<br>*HR (95% CI), P value* | **Multivariable (primary)<sup>†</sup>**<br>*HR (95% CI), P value* | **Multivariable (sensitivity)<sup>‡</sup>**<br>*HR (95% CI), P value* |
|---|---|---|---|
| **ACE inhibitor** | 2.00 (1.20–3.40)<br>*P*=**0.010** | 1.50 (0.84–2.70)<br>*P*=0.200 | 1.30 (0.70–2.70)<br>*P*=0.430 |
| **Cardiac glycoside (digoxin)** | 1.80 (1.10–3.00)<br>*P*=**0.020** | 1.60 (0.94–2.60)<br>*P*=0.080 | 1.70 (0.90–3.10)<br>*P*=0.090 |
| **Diuretic (loop or thiazide)** | 6.00 (3.70–9.70)<br>*P*<**0.001** | 5.30 (3.10–9.00)<br>*P*<**0.001** | 4.00 (2.10–7.50)<br>*P*<**0.001** |
| **Mineralocorticoid receptor antagonist** | 12.40 (7.30–21.00)<br>*P*<**0.001** | 14.30 (6.10–33.60)<br>*P*<**0.001** | — |
| **Beta blocker** | 0.70 (0.18–3.00)<br>*P*=0.700 | 0.70 (0.20–3.00)<br>*P*=0.650 | 1.10 (0.20–5.00)<br>*P*=0.90 |
| **Number of cardiac medications (per +1 class)** | 1.70 (1.50–2.10)<br>*P*<**0.001** | 1.80 (1.50–2.00)<br>*P*<**0.001** | 1.80 (1.30–2.20)<br>*P*<**0.001** |

*Hazard ratios (HR) compare participants exposed to each medication class at the Fontan 1 visit with participants not exposed to that class. **Bold P values** indicate statistical significance (P<0.05).*
<sup>†</sup> Primary multivariable model: adjusted for ventricular morphology, years since Fontan completion at the Fontan 1 visit, and study site.
<sup>‡</sup> Sensitivity multivariable model: primary covariates plus any ventricular dysfunction and moderate or severe atrioventricular valve regurgitation at the Fontan 1 visit. For the cardiac glycoside and beta blocker models, any arrhythmia at Fontan 1 was additionally included. For the medication burden row, prior stroke or thrombosis was additionally included. The mineralocorticoid receptor antagonist analysis was not extended to the sensitivity model owing to the small number of participants exposed (n = 27). The sensitivity model is interpreted as a test of robustness rather than confounder adjustment, as atrioventricular valve regurgitation and ventricular dysfunction may lie on the causal pathway between underlying Fontan circulatory failure and medication prescription.
Multicollinearity was assessed for all multivariable models (variance inflation factor < 5). The proportional hazards assumption was verified using scaled Schoenfeld residuals. Years since Fontan was modeled as a linear term; sensitivity analyses using a restricted cubic spline produced consistent estimates.
**Abbreviations:** CI, confidence interval; HR, hazard ratio.

In the primary multivariable model adjusting for ventricular morphology, years since Fontan, and study site, MRA exposure remained the strongest predictor of the composite endpoint (HR 14.3; 95% CI, 6.1–33.6; *P*<0.001), followed by diuretics (HR 5.3; 95% CI, 3.1–9.0; *P*<0.001). ACE inhibitor (HR 1.5; 95% CI, 0.84–2.7; *P*=0.20) and cardiac glycoside (HR 1.6; 95% CI, 0.94–2.6; *P*=0.08) exposure were no longer significantly associated with the composite endpoint. Cardiac medication burden, modeled as a continuous variable, was independently associated with the composite endpoint (HR per +1 class 1.8; 95% CI, 1.5–2.0; *P*<0.001).

In a sensitivity analysis additionally adjusting for any ventricular dysfunction and moderate or severe AVVR at F1, the diuretic association remained robust (HR 4.0; 95% CI, 2.1–7.5; *P*<0.001). Neither cardiac glycoside (HR 1.7; 95% CI, 0.9–3.1; P=0.09) nor ACE inhibitor (HR 1.3; 95% CI, 0.7–2.7; P=0.43) exposure was significantly associated with the composite endpoint in this model. The medication burden association remained significant in the sensitivity model that additionally included arrhythmia and prior stroke or thrombosis (HR per +1 class 1.8; 95% CI, 1.3–2.2; *P*<0.001).

### Persistent medication exposure and Fontan 3 functional outcomes

Associations between persistent medication exposure and F3 functional outcomes are presented in **Table 3**. Persistent diuretic exposure was associated with a 3.3-fold higher unadjusted odds of any ventricular dysfunction at F3 (OR 3.30; 95% CI, 1.34–8.14; *P*=0.010) and with a 12.1 percentage-point reduction in peak VO^2^ (β −12.07; 95% CI, −19.39 to −4.74; *P*=0.001). After adjustment for ventricular morphology, years since Fontan, AVVR, and study site, the association with ventricular dysfunction attenuated to a non-significant trend (OR 2.38; 95% CI, 0.89–6.39; *P*=0.085), while the association with peak VO^2^ remained significant (β −8.51; 95% CI, −15.63 to −1.39; *P*=0.019), corresponding to an 8.5 percentage-point lower peak VO^2^ in persistently exposed participants. Persistent ACE inhibitor and cardiac glycoside exposure showed no significant association with either ventricular dysfunction or peak VO^2^ in univariable or multivariable analyses.

**Table 3.**
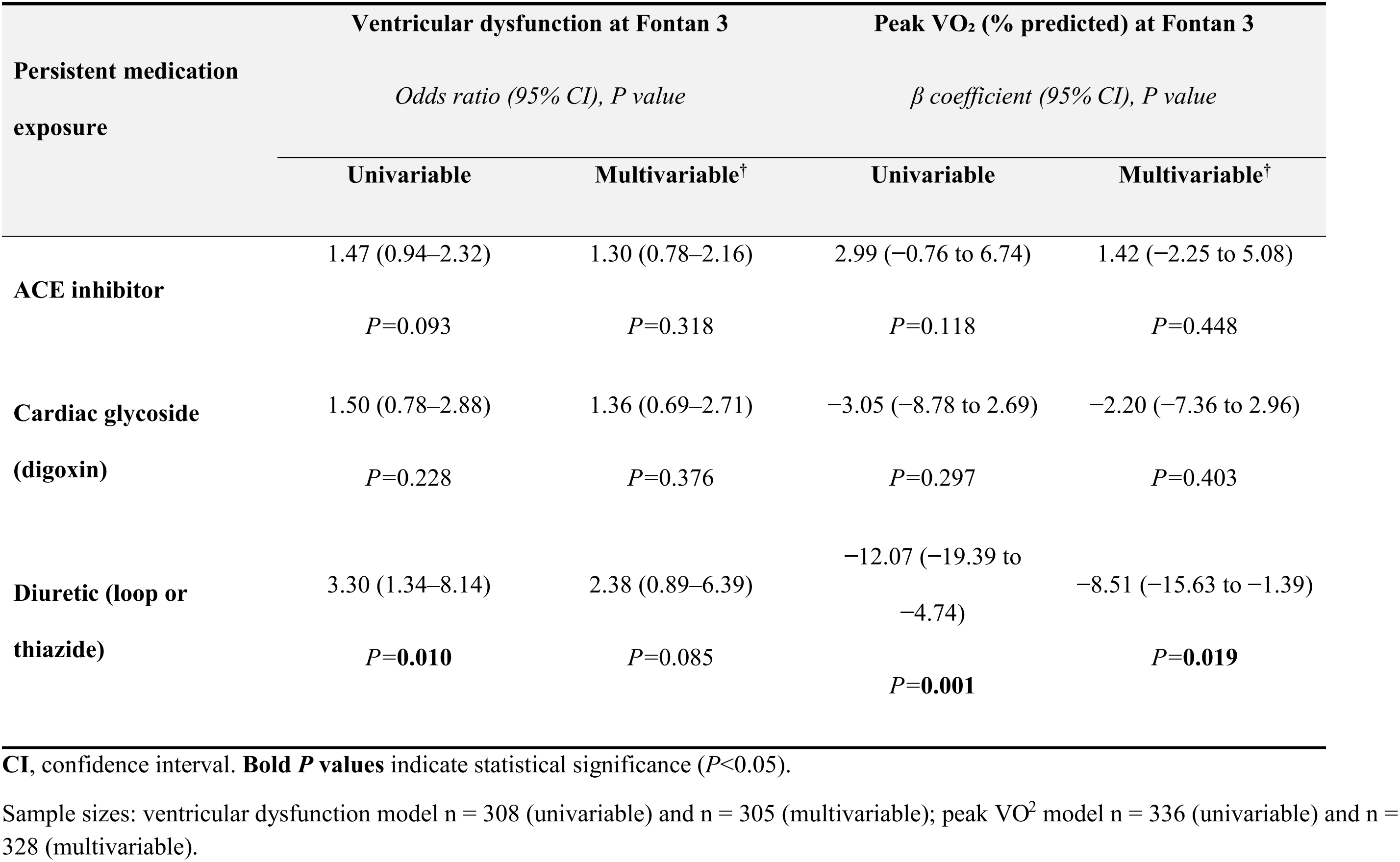
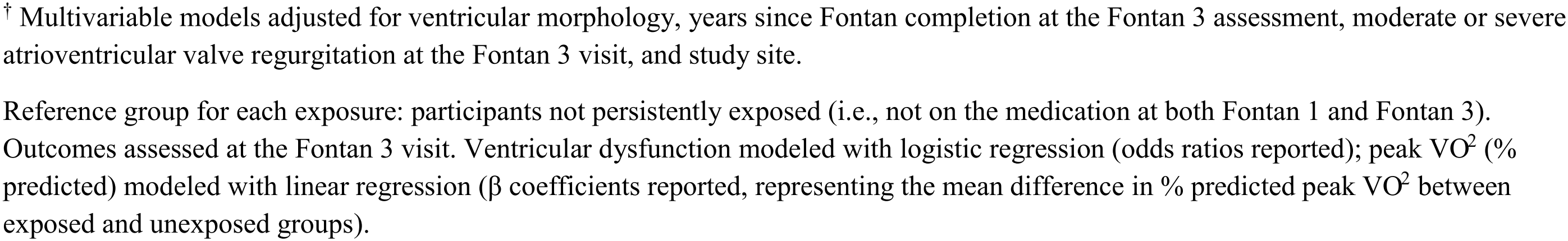
Association of persistent medication exposure with ventricular dysfunction and exercise capacity at Fontan 3. Univariable and multivariable regression results for participants persistently exposed to each medication class (documented use at both the Fontan 1 and Fontan 3 visits) versus those without such exposure.

## DISCUSSION

In this secondary analysis of the PHN Fontan cohort with a median 15.5 years of follow-up after initial enrollment, extending the longitudinal trajectory previously characterized by Atz and colleagues^4^, we make three principal observations regarding cardiac medication exposure and outcomes. First, exposure to diuretics or MRA at the time of F1 identified the patients at highest hazard of death or transplantation, with primary adjusted hazard ratios of 5.3 and 14.3, respectively. Second, *persistent diuretic exposure at both the F1 and F3 timepoints* was independently associated with reduced exercise capacity at F3, with an 8.5 percentage-point lower percent predicted peak VO^2^ in exposed compared with unexposed participants. Third, ACE inhibitor and cardiac glycoside exposure were not independently associated with either survival or functional outcomes after adjustment for ventricular morphology, years since Fontan, and study site, and persistent exposure to either class showed no measurable association with ventricular dysfunction or peak VO^2^.

### Diuretic exposure associated with higher risk of adverse outcomes

The finding that diuretic exposure at the F1 timepoint conferred a 5-fold higher hazard of subsequent death or transplant in our primary adjusted analysis (HR 5.3), with the association persisting at HR 4.0 in a sensitivity analysis that additionally adjusted for concurrent ventricular dysfunction and AVVR, adds to a growing body of evidence from independent Fontan cohorts implicating diuretic exposure as a predictor of adverse outcomes. In a single-center study of 206 adults with Fontan circulation, diuretic use was associated with a 17-fold increase in the hazard of transplant or death (95% CI, 2.3–131.9) and with a divergence in transplant-free survival by 12 years (99% among those not on diuretics versus 54% among those on diuretics).^15^ In a subsequent, larger single-center analysis of 429 adult Fontan patients, loop diuretic use was associated with a hazard ratio of 9.49 for the composite of death or transplantation in a fully adjusted analysis.^16^ Additionally, even diuretic use before Fontan operation was independently associated with both decreased overall late survival and decreased freedom from death or transplant.^17^ Taken together, this consistency across different cohorts strengthens the inference that diuretic exposure is a strong marker of disease severity. This association is best interpreted as indicative rather than causal. Diuretics are often prescribed when patients develop congestive symptoms, which themselves indicate the systemic venous hypertension and low cardiac output that are reflective of the failing Fontan circulation.^15,18^ The robustness of the diuretic signal in our cohort to additional adjustment for echocardiographic markers of ventricular performance and valvular regurgitation, in particular, argues that diuretic exposure captures incremental clinical information, most plausibly related to systemic venous congestion and its downstream effects, that is not fully reflected in these structural measures. Patients with persistent diuretic exposure at both the F1 and F3 timepoints likely represent those with the most refractory congestion. The 8.5 percentage-point lower peak VO^2^ in this group adds objective evidence that chronic congestion in the Fontan patient is accompanied by measurable functional impairment. This finding complements the central observation of Atz et al. that the Fontan cohort as a whole exhibited a decline in percent-predicted peak VO^2^ from 69% to 61% over the 9-year interval between F1 and F3, with poor exercise performance at F1 predicting subsequent mortality.^4^

### Mineralocorticoid receptor antagonist as a marker of severe disease at F1

The very high MRA-associated hazard ratio (14.3 in the primary adjusted analysis) can be explained by the fact that only 27 participants (5.0%) had MRA exposure at F1, which raises concerns about the precision of this estimate; the wide confidence interval (6.1–33.6) reflects this. In the contemporary adult ACHD cohort of Freddo et al., in which MRA was prescribed to a much larger fraction of participants (31.5%), the MRA-outcome association was significant on univariable analysis but did not persist after multivariable adjustment for concurrent medications and comorbidities.^16^ Our finding of a persistent strong association should therefore be interpreted in the context of the very different prescribing era captured by the F1 timepoint (2003–2004), when MRA was newer as a therapy and its use was likely concentrated in the sickest patients.

### ACE inhibitor and cardiac glycoside associations attenuate with adjustment

The progressive attenuation of the ACE inhibitor and cardiac glycoside associations with sequential covariate adjustment, and their lack of association with measured functional outcomes (ventricular dysfunction, peak VO^2^) under persistent exposure, is informative. These two classes were widely used at F1 (57.8% and 26.4%, respectively) and likely reflect a broader range of clinical indications, including prophylactic afterload reduction in single ventricle physiology and heart rate or symptom management. The neutrality of persistent ACE inhibitor exposure for both ventricular dysfunction and peak VO^2^ is consistent with prior trials in pediatric and adult Fontan populations that have failed to demonstrate measurable improvements in functional outcomes.^8,9^

### Medication burden as an accessible marker of risk

Each additional cardiac medication class at F1 was associated with a 1.8-fold higher hazard of death or transplant, independent of ventricular morphology, AVVR, ventricular dysfunction, arrhythmia, and prior thromboembolism. This finding parallels the observation of Freddo et al. that medication burden was strongly associated with adverse outcomes on univariable analysis.^16^ Our persistent association after such adjustment suggests that the F1 medication count captures incremental disease severity that is not fully explained by the measured covariates. From a clinical perspective, the number of cardiac medication classes prescribed to a Fontan patient in adolescence may serve as a simple, point-of-care marker of long-term risk that warrants enhanced surveillance.

## STUDY LIMITATIONS

Several limitations merit discussion. First, this is an observational study, and the associations identified between medication classes and outcomes do not establish causation. The most clinically defensible interpretation is that these medications are markers of underlying disease severity rather than direct contributors to poor outcomes. Second, the PHN Public Use Dataset captures medication *prescription* but not *adherence*, dose, or duration between time points; persistent exposure indicates documented use at two timepoints approximately 9 years apart and could thus reflect inconsistent rather than continuous treatment. Third, the dataset does not capture the specific clinical indication for each medication, limiting our ability to disentangle prophylactic from therapeutic prescribing. Fourth, F3 enrolled only surviving F1 participants who were re-engaged, introducing survival and re-enrollment bias for the persistent exposure analyses; the persistent exposure findings therefore pertain to the subset of Fontan patients who survived to adolescence and young adulthood.

## CONCLUSIONS

In this longitudinal analysis of the PHN Fontan cohort with a median 15.5 years of follow-up, exposure to diuretics or MRA at the F1 study, and persistent diuretic exposure at both the F1 and F3 timepoints, identified the Fontan patients at highest risk for death, transplant, and reduced exercise capacity. ACE inhibitor and cardiac glycoside exposure were not independently associated with improved survival or functional capacity. These findings reinforce the conceptualization of Fontan circulation as one of chronic, progressive circulatory failure and identify diuretic exposure, a readily available, point-of-care indicator, as a marker of the Fontan patients at highest risk for adverse outcomes, warranting intensive surveillance and consideration for advanced therapies.

## Data Availability

The data analysed in this study are publicly available from the Pediatric Heart Network (PHN), funded by the National Heart, Lung, and Blood Institute. We used two PHN public use datasets: the Fontan Cross-Sectional Study Public Use Dataset (https://www.pediatricheartnetwork.org/datasets/?selectedStudy=434) and the Fontan Follow-Up 2 & 3 datasets from the Fontan Longitudinal Study (https://www.pediatricheartnetwork.org/datasets/?selectedStudy=382). Users must register on the PHN website to access the data and agree to the PHN Data Use Policy. The authors did not generate any new primary data.

https://www.pediatricheartnetwork.org/datasets/?selectedStudy=382

## NONSTANDARD ABBREVIATIONS AND ACRONYMS

ACE: angiotensin-converting enzyme
AVVR: atrioventricular valve regurgitation
BNP: B-type natriuretic peptide
CI: confidence interval
F1: F3, Fontan 1 and Fontan 3 cross-sectional studies
HR: hazard ratio
MRA: mineralocorticoid receptor antagonist
OR: odds ratio
PHN: Pediatric Heart Network
VO_2_: oxygen consumption.

